# Sex-Specific Clinical and Imaging Phenotypes in Moderate Aortic Stenosis: A Multicenter Multimodality Study

**DOI:** 10.64898/2026.12.29.26371676

**Authors:** Mustafa Mousa Basha, Mohammed Bahaaeldin, Lin Mahfoud, Gregor Römer, Baravan Al-Kassou, Stephan Nienaber, Jan Wrobel, Ibrahim Hawarri, Sebastian Zimmer, Malte Kelm, Stephan Baldus, Georg Nickenig, Bernardo Franklin, Tobias Zeus, Victor Mauri, Julian A. Luetkens, Jasmin Shamekhi

## Abstract

**Background:** Sex-specific differences in cardiac remodelling and calcification are well described in severe aortic stenosis (AS) but remain insufficiently characterized in patients with moderate AS.

**Objectives:** To investigate sex-specific clinical and imaging phenotypes in patients with moderate AS using multimodality imaging, including echocardiography, calcium scoring computed tomography (CT), and cardiovascular magnetic resonance (CMR).

**Methods:** This prospective multicenter observational study included 435 patients with moderate AS from three German tertiary centers. All patients underwent clinical assessment, laboratory testing, electrocardiography, and echocardiography. Calcium scoring CT was available in 274 patients, of whom 205 also underwent CMR. Clinical and imaging characteristics were compared between women and men.

**Results:** Of 435 patients, 153 (35.2%) were women and 282 (64.8%) were men. Despite comparable aortic valve areas (1.31 ± 0.31 cm² in women vs. 1.35 ± 0.29 cm² in men; p = 0.159), women were older, and more frequently presented with NYHA class III or IV. Echocardiography demonstrated better preserved left ventricular ejection fraction and higher pulmonary artery pressures in women, whereas men showed larger ventricular dimensions. On CT, men exhibited significantly higher aortic valve calcium scores (1399±1076 vs. 829±620; p<0.001) and coronary artery calcium scores (1399 ± 1528 vs. 453±546; p<0.001). CMR revealed larger ventricular volumes, higher left ventricular mass index, and more frequent ischemic late gadolinium enhancement in men (27.0% vs. 8.5%; p=0.004).

**Conclusion:** Moderate AS is associated with distinct sex-specific phenotypes. Men exhibit a predominantly calcific and focal fibrotic remodelling pattern, whereas women demonstrate better preserved systolic function and lower calcification burden. Despite these differences, AS progression over one year did not differ significantly between sexes.

## Introduction

Aortic stenosis (AS) is the most common valvular heart disease in aging populations and a major contributor to cardiovascular morbidity and mortality worldwide (1). The pathobiology of degenerative AS is complex, involving valve fibrosis, inflammation, oxidative stress, angiogenesis, hemorrhage, and osteogenic differentiation (2). While severe AS has been extensively studied, moderate AS has received less attention, despite emerging evidence linking it to adverse cardiovascular outcomes, including increased mortality and heart failure hospitalization (3–5).

The hemodynamic afterload - already present in moderate AS - typically triggers a compensatory increase in left ventricular (LV) mass, initially normalizing wall stress and preserving contractile function. However, LV remodelling is heterogeneous, and maladaptive changes may develop over time, approaching those observed in severe AS (6).

Sex-related differences are increasingly recognized as important determinants of cardiovascular disease presentation, pathophysiology, management, and prognosis (7, 8). In severe AS, women tend to exhibit more concentric LV remodelling with preserved ejection fraction, whereas men more often show eccentric LV hypertrophy and reduced systolic function (9, 10). Women also generally have a lower valvular calcification burden than men (11).

Despite these observations, sex-specific differences in calcification, myocardial remodelling, and fibrosis in moderate AS remain insufficiently characterized, particularly by multimodality imaging. Beyond standard echocardiography, cardiovascular magnetic resonance (CMR) and computed tomography (CT) may help define these differences and their clinical correlates. This study therefore aimed to investigate sex-specific clinical and imaging phenotypes in moderate AS, including structural characteristics and remodelling processes assessed by multimodality cardiac imaging.

## Methods

### Patient population

This multicenter observational cohort study included consecutive patients with moderate AS recruited between January 2023 and December 2025, at three German tertiary heart centers (University Hospital Bonn, University Hospital Cologne and University Hospital Düsseldorf). Data were collected prospectively within the DFG-funded research consortium “Biomarkers and mechanisms of disease progression and outcome in aortic stenosis in humans” (Project C06; DFG project number 397484323; Clinical Trial Number: NCT05851209).

A total of 435 patients with moderate AS were included in the present analysis. Moderate AS was defined according to guideline recommendations based on transthoracic echocardiographic assessment (12). All patients underwent comprehensive clinical evaluation, laboratory testing, electrocardiography, and transthoracic echocardiography.

In a predefined imaging subcohort, 205 patients additionally underwent both calcium scoring CT and CMR, while an additional 69 patients underwent CT imaging only, resulting in a total CT cohort of 274 patients. Image analysis was performed by experienced readers blinded to clinical characteristics.

### Coronary artery and aortic valve calcium scoring

Non-contrast, ECG-gated calcium scoring CT was performed according to a standardized protocol at all participating centers. Images were acquired at a tube voltage of 120 kVp and reconstructed with a slice thickness of 3 mm. Coronary artery calcium (CAC) and aortic valve calcium (AVC) were quantified using the Agatston method and expressed in Agatston units (AU). AVC analysis was performed using syngo.via software (Siemens Healthineers, version VB60L), with only calcifications within the aortic valve delineated for scoring. A representative example of AVC scoring is shown in **Figure 1**.

**Figure 1.**
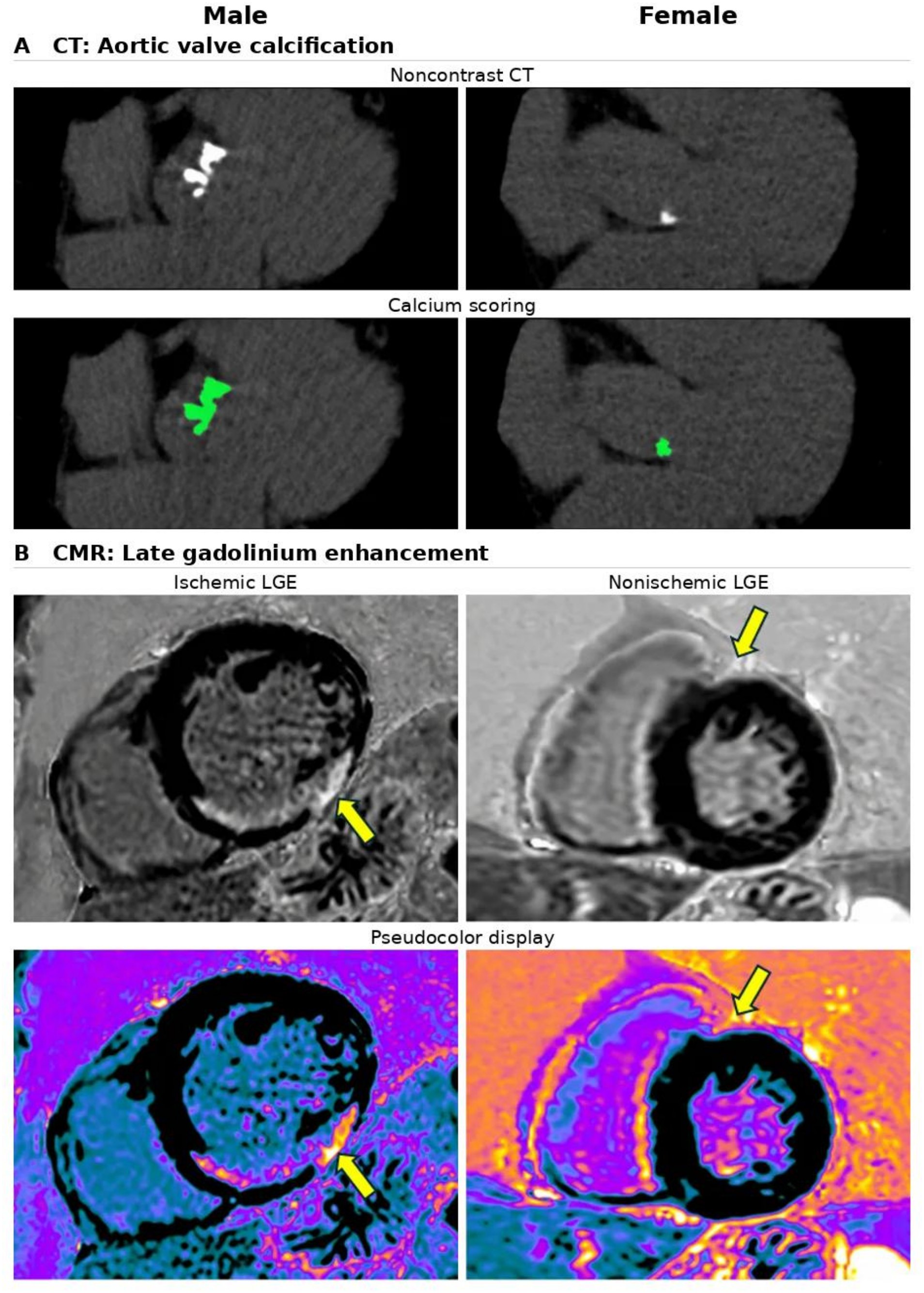
Representative CT and CMR findings in patients with moderate aortic stenosis. **(A)** Noncontrast CT images show aortic valve calcification in a male patient (left) and a female patient (right). The corresponding calcium scoring images highlight segmented calcifications in green. **(B)** Short-axis CMR images show an ischemic pattern of late gadolinium enhancement in a male patient (left) and a nonischemic pattern in a female patient (right). Yellow arrows indicate areas of LGE on the grayscale images and corresponding pseudocolor displays.

### Cardiovascular magnetic resonance (CMR)

CMR examinations were performed according to a standardized imaging protocol across all participating centers. ECG-gated steady-state free-precession cine imaging was performed in short-axis, two-chamber, and four-chamber orientations for assessment of cardiac volumes and function. Myocardial T2 mapping was performed using a gradient- and spin-echo sequence, while T1 mapping was obtained using a modified Look-Locker inversion recovery sequence before and 10 min after contrast administration. T1 and T2 maps were acquired in end-diastolic short-axis orientation at basal, midventricular, and apical levels. Late gadolinium enhancement imaging was performed using phase-sensitive inversion recovery sequences in standard long- and short-axis views following administration of 0.2 mmol/kg of a gadolinium-based contrast agent. Representative CMR images showing an ischemic LGE pattern in a male patient and non-ischemic LGE pattern in female patient with moderate AS are presented in **Figure 1**.

### Statistical analysis

Continuous variables are presented as mean ± standard deviation if normally distributed and as median with inter-quartile range (IQR) if non-normally distributed. Categorical variables are expressed as counts (percentages). Comparisons between groups were performed using Student’s t-test, the Mann–Whitney U test, Fisher’s exact test, or the chi-square test, as appropriate. A two-tailed p-value of <0.05 was considered statistically significant. Statistical analyses were conducted using SPSS Statistics version 30.0 (IBM Corporation, Somers, NY, USA). The investigators initiated the study, had full access to the data and wrote the manuscript.

## Results

### Baseline Characteristics

The analysis comprised 435 patients with moderate AS, including 153 women and 282 men. As shown in **Table 1**, female patients were older than male patients (77.8 ± 9.0 vs. 75.0 ± 11.5 years; p = 0.010), while body mass index was comparable between groups (27.3 ± 5.7 vs. 27.0 ± 4.5 kg/m²; p = 0.663). As expected, female patients had a significantly smaller body surface area (1.78 ± 0.19 vs. 2.01 ± 0.20 m²; p < 0.001).

**Table 1:** Baseline characteristics of patients according to sex.

| Variable | All patients<br>N = 435 | Female | Male | p-value |
|---|---|---|---|---|
| Age | 75.98 ± 10.73 | 77.77 ± 8.99 | 75.02 ± 11.45 | **0.010** |
| BMI | 27.12 ± 4.91 | 27.27 ± 5.71 | 27.04 ± 4.48 | 0.663 |
| BSA | 1.93 ± 0.23 | 1.78 ± 0.19 | 2.01 ± 0.20 | **<0.001** |
| Hypertension | 307 (70.6) | 105 (68.6) | 202 (71.6) | 0.511 |
| Diabetes mellitus | 126 (29.0) | 38 (24.8) | 88 (31.2) | 0.184 |
| Dyslipidemia | 178 (40.9) | 55 (35.9) | 123 (43.6) | 0.127 |
| Coronary artery disease | 224 (51.5) | 64 (41.8) | 160 (56.7) | **0.004** |
| COPD | 53 (12.2) | 22 (14.4) | 31 (11.0) | 0.357 |
| NYHA >II | 106 (24.4) | 47 (30.7) | 59 (20.9) | **0.026** |
| EFT Score > III | 23 (5.3) | 7 (4.6) | 16 (5.7) | 0.823 |
| EuroSCORE II | 2.76 ± 2.98 | 3.01 ± 2.82 | 2.67 ± 3.07 | 0.255 |
| PQ, ms | 184.0 ± 62.7 | 173.6 ± 37.1 | 189.8 ± 72.7 | **0.034** |
| QRS, ms | 109.6 ± 34.8 | 100.6 ± 28.7 | 114.7 ± 36.9 | **<0.001** |
| Creatinine, mg/dL | 1.23 ± 0.80 | 1.08 ± 0.48 | 1.31 ± 0.91 | **<0.001** |
| Hb, g/dL | 13.2 ± 2.0 | 12.6 ± 1.5 | 13.5 ± 2.1 | **<0.001** |
| Leukocytes, ×10<sup>3</sup>/µL | 7.30 ± 2.27 | 7.52 ± 2.16 | 7.19 ± 2.33 | 0.165 |
| Total cholesterol, mg/dL | 156 ± 46 | 171 ± 48 | 149 ± 43 | **<0.001** |
| HDL cholesterol, mg/dL | 54.0 ± 15.1 | 60.8 ± 16.0 | 50.4 ± 13.6 | **<0.001** |
| LDL cholesterol, mg/dL | 84.9 ± 39.7 | 91.4 ± 42.2 | 81.5 ± 37.9 | **0.020** |
| HbA1c, % | 5.97 ± 0.76 | 5.89 ± 0.76 | 6.01 ± 0.77 | 0.218 |
| CRP, mg/L | 2.0 (1.0 / 5.3) | 2.0 (1.0 / 6.0) | 2.0 (1.0 / 4.8) | 0.149 |
| NT-proBNP, pg/ml | 501 (184 / 1262) | 541 (303 / 1478) | 437 (152 / 1205) | **0.010** |
| Troponin, ng/ml | 0.019 (0.013 / 0.034) | 0.017 (0.008 / 0.026) | 0.021 (0.015 / 0.040) | **0.007** |

*Values are mean (± SD), median (IQR 1/3) or n/N (%).*
*BMI = body mass index; BSA = body surface area; COPD = chronic obstructive pulmonary disease; NYHA = New York Heart Association functional class; EFT Score = Essential Frailty Toolset Score; PQ = PR interval; QRS = QRS duration; Hb = hemoglobin; HDL = high-density lipoprotein cholesterol; LDL = low-density lipoprotein cholesterol; HbA1c = glycated hemoglobin; CRP = C-reactive protein; NT-proBNP = N-terminal pro-B-type natriuretic peptide.*

Female patients less frequently had concomitant coronary artery disease (CAD) than male patients (41.8% vs. 56.7%, p = 0.004). In addition, women more often presented with advanced heart failure symptoms, defined as New York Heart Association (NYHA) functional class > II (30.7% vs. 20.9%, p = 0.026).

Regarding electrocardiographic parameters, male patients exhibited longer PQ intervals (173.6 ± 37.1 vs. 189.8 ± 72.7 ms; p = 0.034) and broader QRS durations (100.6 ± 28.7 vs. 114.7 ± 36.9 ms; p < 0.001).

Female patients demonstrated lower creatinine (1.08 ± 0.48 vs. 1.31 ± 0.91 mg/dL; p < 0.001) and lower hemoglobin concentrations (12.6 ± 1.5 vs. 13.5 ± 2.1 g/dL; p < 0.001). In contrast, female patients had significantly higher total cholesterol (171 ± 48 vs. 149 ± 43 mg/dL; p < 0.001), HDL cholesterol (60.8 ± 16.0 vs. 50.4 ± 13.6 mg/dL; p < 0.001), and LDL cholesterol levels (91.4 ± 42.2 vs. 81.5 ± 37.9 mg/dL; p = 0.020). N-terminal pro-B-type natriuretic peptide (NT-proBNP) levels were higher in female patients (541 [303–1478] vs. 437 [152–1205]; p = 0.010), whereas troponin levels were higher in male patients (0.017 [0.008–0.026] vs. 0.021 [0.015–0.040]; p = 0.007). No significant sex-related differences were observed in operative risk, as assessed by the EuroSCORE II.

Supplementary Table S1 summarizes baseline characteristics according to the availability of both CT and CMR. Compared with patients with both examinations available, those with incomplete imaging had higher serum creatinine levels (1.34 ± 1.01 vs. 1.10 ± 0.42 mg/dL, *P* < .001). Patients without complete multimodality imaging also exhibited higher frailty scores, EuroSCORE II values, and NT-proBNP levels.

### Echocardiography

As shown in **Table 2**, female patients exhibited significantly better left ventricular systolic function compared with male patients (58.7 ± 10.0 vs. 55.7 ± 9.3%; p = 0.009). In contrast, male patients showed significantly larger ventricular dimensions, including LVEDD (51.3 ± 16.3 vs. 60.1 ± 20.2 mm; p < 0.001) and LVESD (45.2 ± 17.8 vs. 56.0 ± 22.4 mm; p < 0.001). Regarding aortic stenosis severity, male patients showed higher mean transvalvular gradients (15.1 ± 7.9 vs. 17.2 ± 7.1 mmHg; p = 0.013) and peak gradients (27.0 ± 13.6 vs. 30.5 ± 11.8 mmHg; p = 0.012), whereas aortic valve area was comparable between groups (1.31 ± 0.31 vs. 1.35 ± 0.29 cm²; p = 0.159). Male patients additionally had larger LVOT diameters (20.0 ± 2.2 vs. 21.7 ± 2.0 mm; p < 0.001) and larger right ventricular diameter (34.0 ± 6.1 vs. 37.9 ± 6.8 mm; p < 0.001). In contrast, female patients exhibited significantly higher systolic pulmonary artery pressures (35.8 ± 14.9 vs. 30.3 ± 14.6 mmHg; p = 0.032). TAPSE and left atrial volume index were comparable between groups. One-year echocardiographic follow-up was available for 108 patients. Mean Vmax increased in both men and women, with no statistically significant sex-related difference in the magnitude of progression ( 0.25 ± 0.30 m/s vs. 0.27 ± 0.33; P = 0.778, **Supplementary Figure F1**).

**Table 2:** Transthoracic echocardiographic parameters according to sex.

| Variable | All patients | Female | Male | p-value |
|---|---|---|---|---|
| LVEF, % | 56.7 ± 9.6 | 58.7 ± 10.0 | 55.7 ± 9.3 | **0.009** |
| LVEDD, mm | 57.1 ± 19.2 | 51.3 ± 16.3 | 60.1 ± 20.2 | **<0.001** |
| LVESD, mm | 52.3 ± 21.2 | 45.2 ± 17.8 | 56.0 ± 22.4 | **<0.001** |
| Pmean, mmHg | 16.5 ± 7.4 | 15.1 ± 7.9 | 17.2 ± 7.1 | **0.013** |
| Pmax, mmHg | 29.3 ± 12.5 | 27.0 ± 13.6 | 30.5 ± 11.8 | **0.012** |
| Vmax, m/s | 2.66 ± 0.60 | 2.53 ± 0.68 | 2.73 ± 0.55 | **0.005** |
| LVOT, mm | 21.1 ± 2.2 | 20.0 ± 2.2 | 21.7 ± 2.0 | **<0.001** |
| AVA, cm<sup>2</sup> | 1.34 ± 0.30 | 1.31 ± 0.31 | 1.35 ± 0.29 | 0.159 |
| RV diameter, mm | 36.7 ± 6.8 | 34.0 ± 6.1 | 37.9 ± 6.8 | **<0.001** |
| TAPSE, mm | 21.7 ± 4.8 | 21.3 ± 4.4 | 21.9 ± 5.0 | 0.245 |
| sPAP, mmHg | 32.5 ± 14.9 | 35.8 ± 14.9 | 30.3 ± 14.6 | **0.032** |
| LAVi, mL/m<sup>2</sup> | 38.4 ± 23.9 | 36.2 ± 15.9 | 39.6 ± 27.4 | 0.168 |
| SV, ml | 72.3 ± 25.3 | 63.1 ± 19.7 | 77.4 ± 26.9 | **<0.001** |

*Values are mean (± SD), median (IQR 1/3) or n/N (%).*
*LVEF = left ventricular ejection fraction; LVEDD = left ventricular end-diastolic diameter; LVESD = left ventricular end-systolic diameter; pmean = mean transvalvular pressure gradient; pmax = maximum transvalvular pressure gradient; vmax = peak aortic jet velocity; LVOT = left ventricular outflow tract diameter; AVA = aortic valve area; RV-diameter = right ventricular diameter; TAPSE = tricuspid annular plane systolic excursion; sPAP = systolic pulmonary artery pressure; LAVi = left atrial volume index; SV: Stroke volume.*

### Calcium scoring CT

Calcium scoring CT analysis revealed substantially higher valvular and coronary calcification burden in male patients, as shown in **Table 3**, with significantly higher aortic valve calcium scores (829 ± 620 vs. 1399 ± 1076; p < 0.001) (**Figure 2A**) and coronary artery calcium scores (453 ± 546 vs. 1399 ± 1528; p < 0.001).

**Figure 2.**
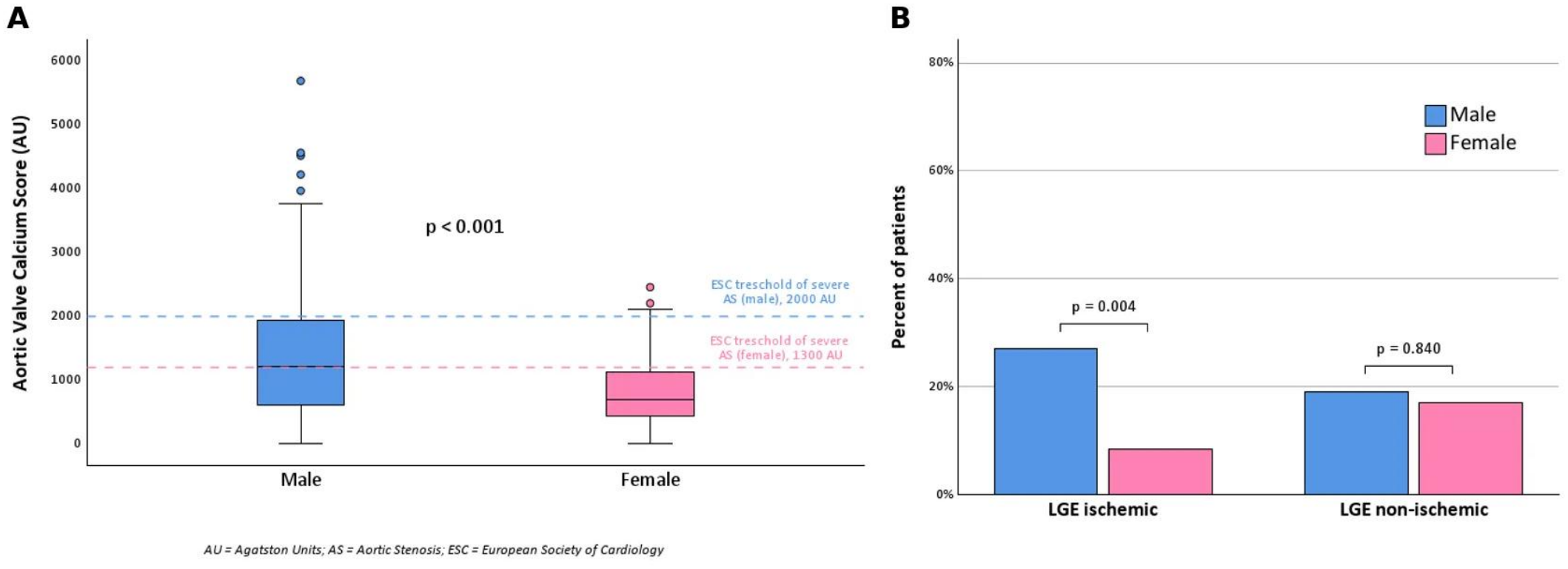
Sex-specific differences in aortic valve calcium scores and late gadolinium enhancement (LGE) patterns. **(A)** Boxplots show medians and interquartile ranges. Aortic valve calcium scores were higher in men than in women (P < 0.001). **(B)** Ischemic LGE patterns were significantly more frequent in male patients (8.5% vs. 27.0%; p = 0.004), whereas non-ischemic LGE patterns were similarly distributed between female and male patients (16.9% vs. 19.0%; p = 0.840).

**Table 3:** Computed tomography and cardiac magnetic resonance imaging parameters according to sex.

| Variable | All patients | Female | Male | p-value |
|---|---|---|---|---|
| Calcium scoring computed tomography |  |  |  |  |
| Aortic valve calcium score, AU | 1264 ± 1017 | 829 ± 620 | 1399 ± 1076 | **<0.001** |
| Coronary artery calcium score, AU | 1174 ± 1391 | 453 ± 546 | 1399 ± 1528 | **<0.001** |
| Cardiac magnetic resonance imaging |  |  |  |  |
| LVM, g | 114.43 ± 38.95 | 88.51 ± 30.03 | 127.00 ± 36.73 | **<0.001** |
| LVEDV, ml | 142.00 ± 57.27 | 115.51 ± 41.59 | 154.85 ± 59.20 | **<0.001** |
| LVESV, ml | 58.59 ± 39.18 | 40.67 ± 21.03 | 67.29 ± 43.27 | **<0.001** |
| LVSV, ml | 83.91 ± 29.00 | 77.04 ± 20.55 | 87.24 ± 32.09 | **0.020** |
| LVEF, % | 59.62 ± 15.70 | 62.60 ± 16.25 | 58.18 ± 15.21 | 0.062 |
| CO, L/min | 5.47 ± 1.87 | 4.93 ± 1.78 | 5.74 ± 1.88 | **0.004** |
| LVMI, g/m<sup>2</sup> | 62.79 ± 14.17 | 54.97 ± 9.99 | 65.69 ± 14.16 | **<0.001** |
| LVEDVI, mL/m<sup>2</sup> | 71.97 ± 22.99 | 65.77 ± 17.36 | 74.26 ± 24.46 | **0.031** |
| LVESVI, mL/m<sup>2</sup> | 29.09 ± 18.85 | 21.46 ± 11.43 | 31.90 ± 20.28 | **<0.001** |
| LVSVI, mL/m<sup>2</sup> | 43.28 ± 10.60 | 44.31 ± 10.04 | 42.91 ± 10.81 | 0.506 |
| COI, L/min/m<sup>2</sup> | 2.83 ± 0.71 | 2.94 ± 0.82 | 2.79 ± 0.66 | 0.272 |
| AVA, cm<sup>2</sup> | 1.53 ± 0.49 | 1.45 ± 0.46 | 1.56 ± 0.50 | **0.135** |
| AVAi, cm<sup>2</sup>/m<sup>2</sup> | 0.79 ± 0.26 | 0.83 ± 0.28 | 0.78 ± 0.24 | **0.191** |
| Basal native T1, ms | 1092.7 ± 135.8 | 1125.0 ± 139.7 | 1077.6 ± 131.4 | **0.023** |
| Midventricular native T1, ms | 1085.3 ± 136.8 | 1118.5 ± 140.7 | 1069.5 ± 132.6 | **0.020** |
| Apical native T1, ms | 1081.1 ± 148.4 | 1121.4 ± 158.7 | 1062.5 ± 140.3 | **0.011** |
| Native T1 Z-score | 0.86 ± 1.82 | 0.86 ± 1.88 | 0.84 ± 1.68 | 0.951 |
| Basal T2, ms | 51.2 ± 9.48 | 49.93 ± 11.36 | 51.82 ± 8.53 | 0.200 |
| Midventricular T2, ms | 50.98 ± 9.94 | 49.62 ± 10.92 | 51.62 ± 9.41 | 0.196 |
| Apical T2, ms | 51.23 ± 10.07 | 49.17 ± 14.33 | 52.16 ± 7.32 | 0.060 |
| T2 Z-score | 0.24 ± 1.35 | 0.35 ± 1.25 | 0.01 ± 1.51 | 0.121 |

*Values are mean (± SD), median (IQR 1/3) or n/N (%).*
*MR = magnetic resonance imaging; LVM = left ventricular mass; LVEDV = left ventricular end-diastolic volume; LVESV = left ventricular end-systolic volume; LVSV = left ventricular stroke volume; LVEF = left ventricular ejection fraction; CO = cardiac output; LVMI = left ventricular mass index; LVEDVI = left ventricular end-diastolic volume index; LVESVI = left ventricular end-systolic volume index; LVSVI = left ventricular stroke volume index; COI = cardiac output index; AVA = aortic valve area; AVAi = BSA-indexed AVA; LGE = late gadolinium enhancement; T1 = native and post-contrast T1 relaxation time; T2 = T2 relaxation time.*

### Cardiovascular Magnetic Resonance Findings (CMR)

CMR showed marked sex-specific differences in ventricular morphology and remodelling patterns, as shown in **Table 3**. Male patients exhibited significantly larger cardiac dimensions, including left ventricular mass index (54.97 ± 9.99 vs. 65.69 ± 14.16 g/m²; p < 0.001), left ventricular end-diastolic volume index (65.77 ± 17.36 vs. 74.26 ± 24.46 mL/m²; p = 0.031), and left ventricular end-systolic volume index (21.46 ± 11.43 vs. 31.90 ± 20.28 mL/m²; p < 0.001). Cardiac output was also significantly higher in male patients (4.93 ± 1.78 vs. 5.74 ± 1.88 L/min; p = 0.004), whereas left ventricular ejection fraction tended to be higher in female patients (62 ± 16 vs. 58 ± 15%; p = 0.062). Indexed cardiac output did not differ significantly between sexes (p = 0.272).

Ischemic late gadolinium enhancement (LGE) patterns were significantly more frequent in men (8.5% vs. 27.0%; p = 0.004), whereas non-ischemic LGE patterns were similarly distributed between women and men (16.9% vs. 19.0%; p = 0.840), as shown in **Figure 2B**. The LGE phenotype differed significantly between sexes: subendocardial enhancement was more prevalent in men (5.1% vs. 16.7%; p = 0.034), transmural enhancement was numerically higher in men without reaching statistical significance (3.4% vs. 10.3%; p = 0.150), and midmyocardial enhancement was comparable between sexes (16.9% vs. 16.7%; p = 1.000).

In unadjusted analyses, women showed higher absolute native T1 values than men across basal (1125.0 ± 139.7 vs. 1077.6 ± 131.4 ms; p = 0.023), midventricular (1118.5 ± 140.7 vs. 1069.5 ± 132.6 ms; p = 0.020), and apical segments (1121.4 ± 158.7 vs. 1062.5 ± 140.3 ms; p = 0.011). However, center-specific T1 Z-scores were virtually identical between females and males (0.86 ± 1.88 vs. 0.84 ± 1.68; p = 0.951). Thus, the unadjusted differences in absolute native T1 values were not confirmed after accounting for center-specific variation.

## Discussion

To the best of our knowledge, the present study is the first to comprehensively characterize sex-specific phenotypes in moderate aortic stenosis using integrated multimodality imaging. The main findings can be summarized as follows:

1. Female patients more frequently presented with advanced heart failure symptoms and higher NTproBNP.
2. Echocardiography demonstrated better left ventricular systolic function and higher pulmonary artery pressures in female patients, whereas male patients showed larger ventricular dimensions and higher gradients, consistent with more advanced structural cardiac remodelling.
3. On calcium scoring CT, men exhibited a substantially higher calcification burden of both the aortic valve and coronary arteries compared with women.
4. Male patients showed more pronounced structural remodelling, with larger ventricular dimensions and a higher prevalence of ischemic and subendocardial myocardial fibrosis on CMR.

Moderate AS is associated with a 2.5-fold higher risk of all-cause death compared with individuals with no or mild AS (13). Sex-related differences in AS progression and myocardial response are increasingly recognized. Previous studies have shown that women with mild-to-moderate AS exhibit slower hemodynamic progression than men (14), suggesting that sex influences the relationship between valvular calcification, myocardial fibrosis, LV remodelling, and hemodynamic severity of AS (15–17).

Irrespective of AS severity, men are more likely to have concomitant CAD, which may contribute to progressive myocardial dysfunction, ischemic injury, and maladaptive LV remodelling (18). CAD has also been identified as an independent predictor of cardiac death in patients with moderate AS (19). This higher ischemic burden may partly explain the more advanced remodelling observed in male patients. Genome-wide expression studies have further shown that maladaptive LV remodelling is more frequent in men and associated with greater activation of profibrotic and inflammatory pathways, including increased expression of myosin light chain 4 (MYL4), natriuretic peptide A (NPPA), and myocyte enhancer factor 2A (MEF2A). In contrast, the female myocardium appears to suppress fibrosis-related and inflammatory signaling (20). Women with AS may develop symptoms despite less pronounced remodelling, potentially related to higher wall stress and filling pressures (21), consistent with our observation of more advanced heart failure symptoms in women.

LV cavity dilatation and increased wall stress have been shown to occur predominantly in men (22). Men more frequently exhibit eccentric hypertrophy accompanied by greater myocardial fibrosis (23), whereas women exhibit more concentric remodelling with preserved systolic function (24). Our observations suggest that these sex-specific remodelling pathways are already evident during the moderate stage of AS. Female patients demonstrated higher LVEF despite smaller ventricular dimensions, whereas male patients exhibited significantly larger LV cavities, supporting the concept that these divergent remodelling pathways are established before progression to severe AS.

Coronary artery calcium (CAC) is an established marker of systemic atherosclerotic burden (25, 26), while aortic valve calcium scoring by CT has become an important imaging biomarker for AS severity and prognosis (27-29). Particularly in patients with low-flow, low-gradient AS and reduced LVEF, CT-derived aortic valve calcium scoring has become an essential complementary diagnostic tool when echocardiographic findings are inconclusive (30). Sex-specific thresholds for aortic valve calcium scoring (≥1,200 AU in women and ≥2,000 AU in men) accurately identify severe AS and provide powerful prognostic information (31, 32). These thresholds are incorporated into the current ESC/EACTS guidelines for the management of valvular heart disease (30). Extending these observations to moderate AS, our study demonstrated that male patients already exhibit significantly higher aortic valve and coronary artery calcification despite comparable aortic valve area. This finding is consistent with previous CT studies reporting higher valvular and coronary calcification burdens in men with severe AS (33, 34).

Myocardial fibrosis in AS is heterogeneous and generally comprises three principal patterns: replacement fibrosis, microscars, and diffuse interstitial fibrosis. CMR using late gadolinium enhancement (LGE) and extracellular volume (ECV) imaging has become the reference standard for characterizing these myocardial alterations and provides important prognostic information regarding myocardial adaptation to pressure overload (35). In addition, native T1 mapping has emerged as a sensitive marker of diffuse interstitial fibrosis, demonstrating good correlation with histologically confirmed myocardial fibrosis in severe AS (36). Previous CMR studies in severe AS have further demonstrated marked sex differences in myocardial remodelling that are not fully appreciated by echocardiography alone. Men exhibit more pronounced geometric remodelling and focal fibrosis, whereas women tend to demonstrate greater diffuse myocardial fibrosis reflected by higher ECV values (22, 9). Moreover, patients with severe AS, who develop LV hypertrophy (37) or LGE (38) have an increased risk of mortality.

Although females exhibited higher absolute segmental native T1 values, this finding was not confirmed using center-standardized T1 Z-scores. Z-score normalization can improve the comparability of myocardial T1 and T2 values across different MRI systems and field strengths (39), emphasizing the need to read and calibrate MRI values with respect to patient characteristics to avoid misdiagnosis (40).

Our study extends these observations to patients with moderate AS. Female patients demonstrated lower calcific burden and fewer ischemic scars. In contrast, male patients exhibited larger ventricular dimensions together with a substantially higher prevalence of ischemic and subendocardial LGE, indicating a predominance of focal replacement fibrosis and more advanced structural remodelling.

Our findings suggest that men and women follow distinct biological remodelling pathways as early as moderate AS. Whereas men appear to develop a predominantly macroscopic phenotype characterized by greater calcification, ventricular enlargement, and focal myocardial fibrosis. These complementary findings underscore the value of integrated multimodality imaging for identifying sex-specific myocardial adaptation beyond conventional echocardiographic assessment and may contribute to improved phenotyping, individualized risk stratification, and future sex-specific management strategies in patients with moderate AS.

## Limitations

This study has several limitations. First, because this was an observational study, causal relationships between sex-specific imaging phenotypes and disease progression cannot be established. Second, although all patients underwent comprehensive clinical assessment and echocardiography, calcium scoring CT and CMR were performed only in a predefined imaging subcohort (Supplementary Table S1). Finally, longitudinal follow-up imaging was incomplete at the time of analysis, limiting our ability to assess the temporal evolution and prognostic significance of the observed sex-specific remodelling patterns.

## Conclusion

In patients with moderate aortic stenosis, multimodality imaging revealed distinct sex-specific phenotypes characterized by different patterns of cardiac remodelling, calcification, and myocardial tissue alterations. Male patients demonstrated a predominantly calcific and focal fibrotic phenotype, with higher valvular and coronary calcium burden and more frequent ischemic and subendocardial LGE patterns. In contrast, female patients showed better preserved systolic function, lower calcific burden and less focal fibrosis. Despite these differences, no significant sex-related difference in AS progression was observed over one year. These findings support the concept of sex-specific remodelling pathways in moderate AS and highlight the potential value of sex-oriented multimodality imaging approaches beyond echocardiography and calcification assessment alone.

## Data Availability

All data produced in the present study are available upon reasonable request to the authors

## Abbreviations and Acronyms

AS: Aortic Valve Stenosis
AVA: aortic valve area
BMI: body mass index
BSA: body surface area
CMR: cardiovascular magnetic resonance
COI: cardiac output index
CT: computed tomography
eGFR: estimated glomerular filtration rate
LGE: late gadolinium enhancement
T1: native T1 relaxation time

---

**Supplementary Table S1:**
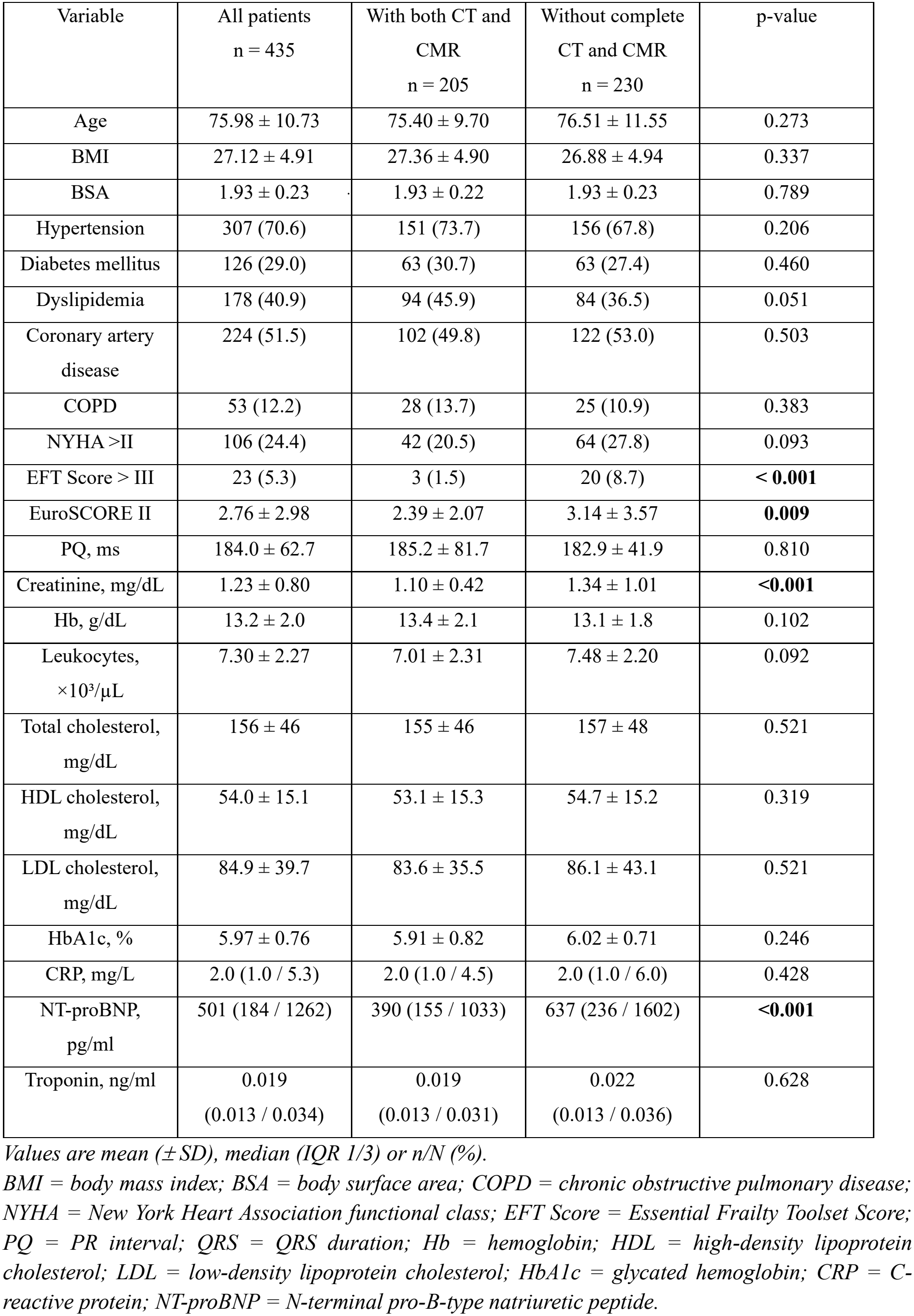
Baseline characteristics according to availability of CT and CMR data.

| Variable | All patients<br>n = 435 | With both CT and CMR<br>n = 205 | Without complete CT and CMR<br>n = 230 | p-value |
|---|---|---|---|---|
| Age | 75.98 ± 10.73 | 75.40 ± 9.70 | 76.51 ± 11.55 | 0.273 |
| BMI | 27.12 ± 4.91 | 27.36 ± 4.90 | 26.88 ± 4.94 | 0.337 |
| BSA | 1.93 ± 0.23 | 1.93 ± 0.22 | 1.93 ± 0.23 | 0.789 |
| Hypertension | 307 (70.6) | 151 (73.7) | 156 (67.8) | 0.206 |
| Diabetes mellitus | 126 (29.0) | 63 (30.7) | 63 (27.4) | 0.460 |
| Dyslipidemia | 178 (40.9) | 94 (45.9) | 84 (36.5) | 0.051 |
| Coronary artery disease | 224 (51.5) | 102 (49.8) | 122 (53.0) | 0.503 |
| COPD | 53 (12.2) | 28 (13.7) | 25 (10.9) | 0.383 |
| NYHA >II | 106 (24.4) | 42 (20.5) | 64 (27.8) | 0.093 |
| EFT Score > III | 23 (5.3) | 3 (1.5) | 20 (8.7) | **< 0.001** |
| EuroSCORE II | 2.76 ± 2.98 | 2.39 ± 2.07 | 3.14 ± 3.57 | **0.009** |
| PQ, ms | 184.0 ± 62.7 | 185.2 ± 81.7 | 182.9 ± 41.9 | 0.810 |
| Creatinine, mg/dL | 1.23 ± 0.80 | 1.10 ± 0.42 | 1.34 ± 1.01 | **<0.001** |
| Hb, g/dL | 13.2 ± 2.0 | 13.4 ± 2.1 | 13.1 ± 1.8 | 0.102 |
| Leukocytes, ×10<sup>3</sup>/µL | 7.30 ± 2.27 | 7.01 ± 2.31 | 7.48 ± 2.20 | 0.092 |
| Total cholesterol, mg/dL | 156 ± 46 | 155 ± 46 | 157 ± 48 | 0.521 |
| HDL cholesterol, mg/dL | 54.0 ± 15.1 | 53.1 ± 15.3 | 54.7 ± 15.2 | 0.319 |
| LDL cholesterol, mg/dL | 84.9 ± 39.7 | 83.6 ± 35.5 | 86.1 ± 43.1 | 0.521 |
| HbA1c, % | 5.97 ± 0.76 | 5.91 ± 0.82 | 6.02 ± 0.71 | 0.246 |
| CRP, mg/L | 2.0 (1.0 / 5.3) | 2.0 (1.0 / 4.5) | 2.0 (1.0 / 6.0) | 0.428 |
| NT-proBNP, pg/ml | 501 (184 / 1262) | 390 (155 / 1033) | 637 (236 / 1602) | **<0.001** |
| Troponin, ng/ml | 0.019 (0.013 / 0.034) | 0.019 (0.013 / 0.031) | 0.022 (0.013 / 0.036) | 0.628 |

*Values are mean (± SD), median (IQR 1/3) or n/N (%).*
*BMI = body mass index; BSA = body surface area; COPD = chronic obstructive pulmonary disease; NYHA = New York Heart Association functional class; EFT Score = Essential Frailty Toolset Score; PQ = PR interval; QRS = QRS duration; Hb = hemoglobin; HDL = high-density lipoprotein cholesterol; LDL = low-density lipoprotein cholesterol; HbA1c = glycated hemoglobin; CRP = C-reactive protein; NT-proBNP = N-terminal pro-B-type natriuretic peptide.*

**Supplementary Figure F1:**
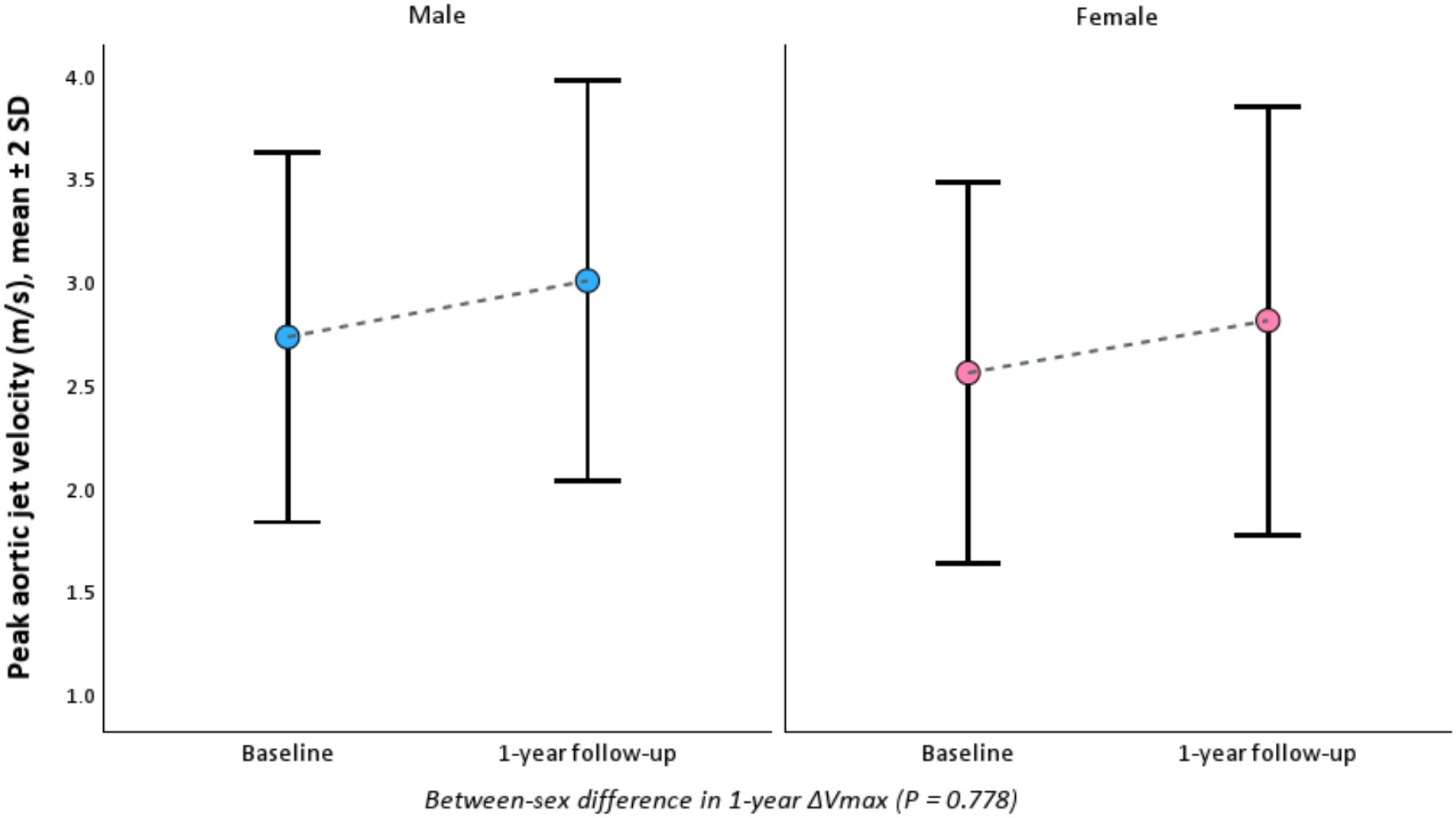
Sex-specific changes in peak aortic jet velocity over one year. Points represent mean Vmax values for patients with paired measurements. Error bars indicate ± 2 standard deviations. Within-patient changes in Vmax from baseline to 1 year between men and women was not significant (p = 0.778).

